# GLP-1 receptor agonist initiation and psychiatric instability in borderline personality disorder: A propensity-matched cohort study

**DOI:** 10.64898/2026.12.16.26370710

**Authors:** Brady Morgan

**Affiliations:** Department of Psychiatry and Behavioral Health, Penn State College of Medicine, Hershey, Pennsylvania, United States of America

## Abstract

Borderline personality disorder has no approved pharmacotherapy and carries high suicide risk. Glucagon-like peptide-1 (GLP-1) receptor agonists act on brain circuits involved in impulsivity and reward. Studies relying on suicide attempt diagnosis codes may undercount intentional overdose. The purpose of this study is to examine the association between GLP-1 receptor agonist initiation and psychiatric instability in borderline personality disorder, separating suicide-related outcomes by mechanism and time period. This is a retrospective, new-user, active comparator cohort study using the TriNetX Research Network. Adults initiating a GLP-1 receptor agonist were propensity matched on 28 covariates with adults initiating a sodium-glucose cotransporter-2 (SGLT2) inhibitor, excluding exposure to the comparator class. The primary outcome was a 365-day composite of suicide attempt and poisoning codes. The matched cohort included 2,367 patients per group (mean age 51.1 years; 73.5% female). GLP-1 initiation was associated with lower risk of the primary composite (9.4% vs 12.9%; odds ratio [OR] 0.70, 95% confidence interval [CI] 0.58–0.84). Suicide attempt codes alone showed no significant association (OR 0.91, 95% CI 0.56–1.49). The composite association was driven by intentional drug poisoning codes (OR 0.69; hazard ratio 0.67; p<0.001). Hospitalization (OR 0.66), emergency department visits (OR 0.81), and psychiatric diagnostic evaluations (OR 0.55) were also lower. Differences in hospitalization and new psychiatric medication starts were largest during days 1–90. At three years, the primary composite remained lower (OR 0.84). An upper respiratory infection negative control indicated differences in care-seeking that increased over time. GLP-1 receptor agonist initiation was associated with reduced psychiatric instability in borderline personality disorder across several measures.

## Introduction

Borderline personality disorder (BPD) affects approximately 1–3% of the population and carries a lifetime suicide attempt rate exceeding 70% and completed suicide rate of 8–10% [1]. It is often cited exceeding 10% in prevalence in outpatient mental health clinics [2]. Despite this disease burden, no pharmacological agent has received FDA approval for BPD treatment, and pharmacotherapy remains entirely off-label. The APA practice guideline from 2024 recommends that pharmacotherapy is primarily utilized for co-occurring illnesses or in a time-limited fashion only to acutely treat specific symptoms [3]. This evidence gap is particularly consequential given that BPD patients in clinical practice receive high rates of polypharmacy, predominantly antipsychotics and mood stabilizers, with modest and inconsistent efficacy for core symptom domains [3].

The emergence of GLP-1 receptor agonists as a major therapeutic class has been accompanied by growing recognition that their effects extend substantially beyond glycemic and weight regulation. GLP-1 receptors are expressed in mesolimbic structures including the nucleus accumbens, ventral tegmental area, and prefrontal cortex — regions central to impulse regulation, reward processing, and emotional decision-making [4]. Preclinical and early human data suggest that GLP-1 receptor agonism attenuates dopaminergic reward signaling, reduces cue-induced craving, and modulates executive function [5]. These mechanisms are of direct pathophysiological relevance to BPD, in which dysregulation of precisely these neural systems underlies impulsive self-harm, affective instability, and reward-seeking behavior.

The evolving literature on GLP-1 agents and suicidality illustrates the methodological complexity of this question. Following early pharmacovigilance signals, subsequent real-world analyses have produced inconsistent findings [6]. A critical and largely unaddressed issue is that most studies operationalize suicidality using T14.91 — the ICD-10-CM code for suicide attempt. In psychiatric populations, and in BPD specifically, intentional overdose with prescribed medications is the predominant mechanism of self-poisoning [7]. ICD-10-CM records such events using T36–T50 mechanism codes (typically with a character specifying self-harm) [8].

Studies relying exclusively on T14.91 may systematically undercount the most clinically prevalent presentation. We pre-specified a component analysis to directly examine this question.

This is a propensity-matched cohort study using the TriNetX Research Network to examine the association between GLP-1 receptor agonist initiation and psychiatric instability in patients with BPD, using SGLT2 inhibitor initiation as an active comparator with no established central nervous system mechanism. We hypothesized that GLP-1 initiation would be associated with reduced psychiatric instability and that outcome operationalization would materially affect observed associations with suicide-related endpoints.

## Materials and methods

### Data source and study design

This is a retrospective, new-user, active comparator, propensity-matched cohort study using the TriNetX Research Network (TriNetX LLC, Cambridge, MA), a federated real-world data platform aggregating electronic health record data from 112 contributing health care organizations comprising approximately 146 million patients, queried on March 22, 2026. Data elements include ICD-10-CM diagnoses, CPT procedures, ATC and RxNorm medications, laboratory values, and encounter types.

### Ethics statement

This study used only de-identified aggregate data accessible through the TriNetX federated analytics platform, and institutional review board approval was not required. Informed consent was not obtained because the investigators had no access to identifiable patient information.

### Cohort definition, mutual exclusion, and index event

Cohort 1 comprised patients with ICD-10-CM F60.3 (borderline personality disorder) initiating any GLP-1 receptor agonist (ATC A10BJ: semaglutide, liraglutide, dulaglutide, exenatide), from whom patients with any SGLT2 inhibitor exposure within 3 years of BPD diagnosis were excluded. Cohort 2 comprised patients with F60.3 initiating any SGLT2 inhibitor (ATC A10BK: empagliflozin, dapagliflozin, canagliflozin, ertugliflozin), from whom patients with any GLP-1 receptor agonist exposure within 3 years of BPD diagnosis were excluded. This design ensures pharmacologically distinct comparison groups by eliminating patients with exposure to the comparator drug class, preserving the integrity of the active comparator framework. SGLT2 inhibitors were selected as the active comparator because they represent a contemporary cardiometabolic drug class with demonstrated use in patients with serious mental illness for metabolic management and no established direct central nervous system mechanism.

The index date was defined as the first prescription for the index drug occurring on or after the F60.3 diagnosis, operationalizing prescriber awareness of BPD at the time of prescription. This temporal requirement is particularly important in BPD, where formal diagnosis characteristically lags clinical onset by years due to diagnostic reticence and stigma. Cohort construction is shown in Fig 1.

**Fig 1.**
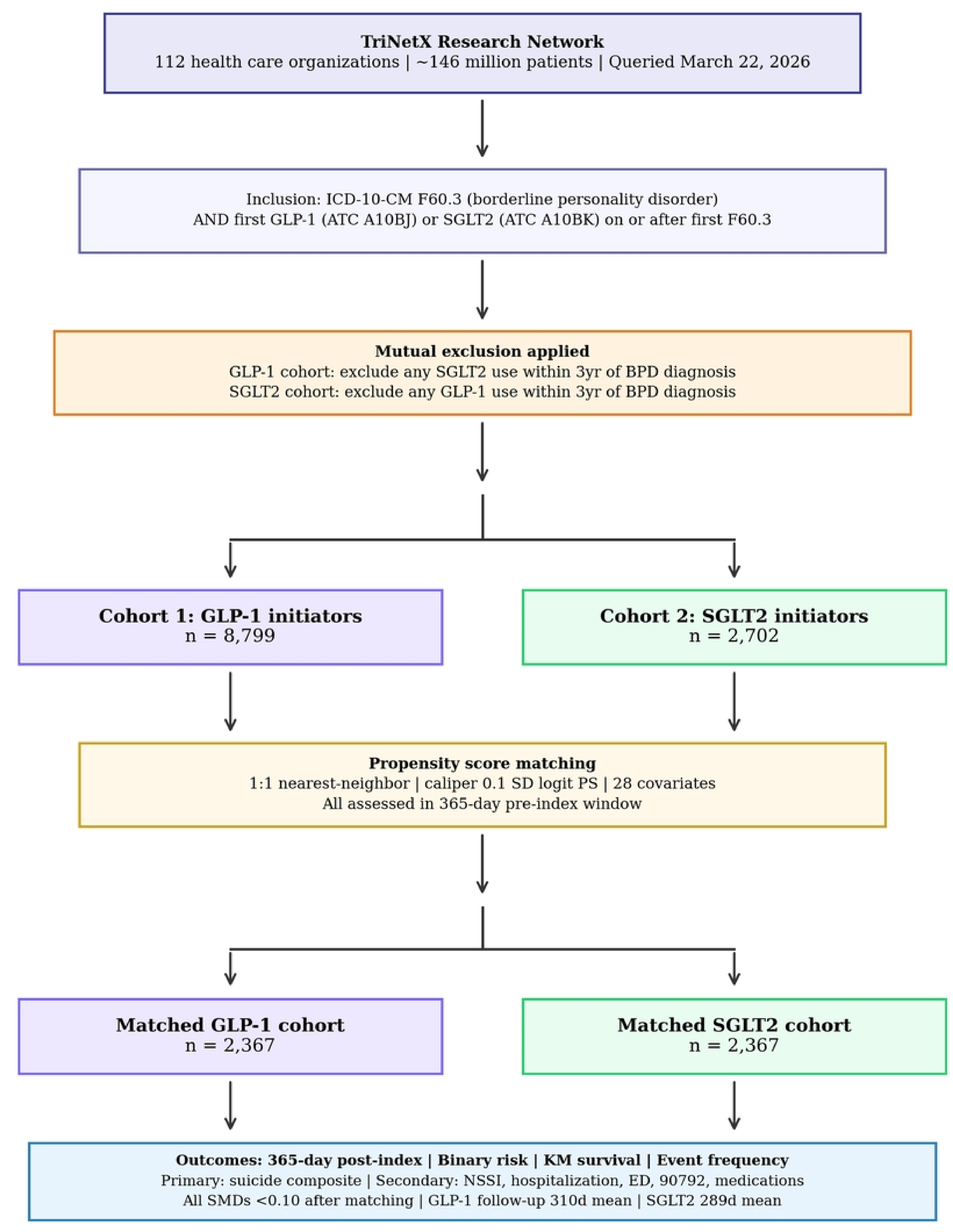
Cohort construction flow diagram. Flow diagram showing identification and propensity score matching of patients with borderline personality disorder (ICD-10-CM F60.3) initiating GLP-1 receptor agonists versus SGLT2 inhibitors in the TriNetX Research Network (queried March 22, 2026). Patients with any exposure to the comparator drug class within 3 years of BPD diagnosis were excluded from each cohort to ensure pharmacologically distinct comparison groups. Final matched cohort: n=2,367 per group.

### Propensity score matching and covariate assessment

Propensity scores were estimated using logistic regression, with 1:1 nearest-neighbor matching without replacement using a caliper width of 0.1 pooled standard deviations of the logit-transformed propensity score. Twenty-eight covariates were assessed in the 365 days prior to the index date, including: age; sex; race and ethnicity; mood disorders (F30–F39); anxiety disorders (F40–F48); PTSD (F43.1); substance use disorders (F10–F19); obesity (E65–E68); type 1 and 2 diabetes (E10, E11); hypertension (I10); ischemic heart disease (I20–I25); prior suicide attempt (T14.91); prior intentional drug poisoning (T36–T50); prior toxic exposure (T51–T65); prior nonsuicidal self-injury (R45.88, Z91.51, Z91.52, X71–X83); antidepressant (CN600), antipsychotic (CN700), lithium (CN750); lamotrigine; valproate (CN400); CPT 90792 utilization; emergency department visits; and inpatient encounters. Balance was assessed using standardized mean differences (SMD), with SMD <0.10 considered adequate.

### Outcomes

The primary outcome was a composite of suicide attempt and intentional poisoning (T14.91, T36–T50, T51–T65) assessed over 365 days post-index. A pre-specified component analysis examined T14.91, T36–T50, and T51–T65 individually, motivated by the hypothesis that intentional drug overdose, the dominant self-harm mechanism in BPD, is differentially captured by T36–T50 rather than T14.91 in emergency coding practice.

Secondary outcomes included: NSSI (R45.88, Z91.52, X78.0XXA–X78.9XXA); all-cause inpatient hospitalization; emergency department visits; psychiatric diagnostic evaluation (CPT 90792); and new psychiatric medication starts (antidepressants, antipsychotics, lithium, lamotrigine, valproate). Upper respiratory infection (J00–J06) was a pre-specified negative control outcome to assess residual confounding by care-seeking behavior, with the a priori prediction that care-seeking confounding would produce more URI diagnoses in the more health-engaged group.

### Statistical analysis

Analyses were performed on the TriNetX platform. For each outcome, three complementary analyses were performed: binary risk comparison (risk difference, risk ratio, odds ratio with 95% CIs); time-to-first-event (Kaplan-Meier survival with log-rank testing and Cox proportional hazards regression); and frequency analysis (t-test on event counts among patients with at least one occurrence). The proportional hazards assumption was assessed using the Schoenfeld residuals test.

For outcomes with proportional hazards violations (Schoenfeld p<0.05), pre-specified time-stratified analyses were conducted over days 1–90 and days 91–365 post-index, with the 90-day split selected a priori based on the GLP-1 pharmacodynamic titration period and visual inspection of Kaplan-Meier curves. Both strata used the primary matched cohort (n=2,367 per group), with all matched patients having sufficient follow-up data in both windows. Within each stratum, proportional hazards were reassessed; where violated, binary ORs and end-of-stratum survival probabilities are reported as primary effect estimates rather than hazard ratios. As a pre-specified sensitivity analysis, all primary and secondary outcomes were repeated using a 3-year (1095-day) post-index observation window. Results are reported in S1 Table. To directly characterize ambulatory healthcare contact patterns given the observed negative control findings, a post-hoc analysis of all-cause ambulatory visit rates (HL7 visit type AMB) was conducted over a 3-year observation window; this analysis was conducted in a slightly modified re-matched cohort (n=2,357 per group) due to minor variation in contributing health care organization response at the time of that query, with all post-match SMDs confirmed below 0.10. A significance threshold of p<0.05 was used throughout.

### Use of artificial intelligence tools

During manuscript preparation, the author used Claude Sonnet 5.5 (Anthropic) to assist with figure creation, grammatical editing, and manuscript formatting. The tool was not used for study design, analysis, interpretation, or conclusions. The author reviewed and edited all output and take full responsibility for the content of the manuscript.

## Results

### Cohort characteristics

Before matching, 8,799 GLP-1 and 2,702 SGLT2 patients with BPD were identified from 69 contributing health care organizations. The smaller SGLT2 cohort relative to GLP-1 reflects the greater clinical prevalence of combination GLP-1 and SGLT2 prescribing in metabolically complex patients, which resulted in more SGLT2 patients having concurrent GLP-1 exposure and thus meeting the exclusion criterion. Pre-match cohorts differed substantially on expected dimensions (Table 1): GLP-1 patients were younger (mean 42.7 vs 52.3 years), more likely female (86.0% vs 68.8%), more likely to have obesity (57.5% vs 41.3%), and less likely to have type 2 diabetes (40.9% vs 63.4%), ischemic heart disease (7.5% vs 30.3%), or substance use disorder (30.5% vs 44.4%). Mean follow-up was 310 days (GLP-1) and 289 days (SGLT2); median follow-up was 365 days in both groups. After 1:1 propensity matching, 2,367 patients per group were retained. All 28 matching variables achieved SMD <0.10 (maximum SMD 0.065, anxiety disorders). Matched cohorts were well-balanced across psychiatric comorbidities, prior self-harm history, medication use, and utilization.

**Table 1.** Cohort characteristics before and after propensity score matching.

| **Characteristic** | **Pre-match GLP-1 (n=8,799)** | **Pre-match SGLT2 (n=2,702)** | **SMD** | **Post-match GLP-1 (n=2,367)** | **Post-match SGLT2 (n=2,367)** | **SMD** |
|---|---|---|---|---|---|---|
| Demographics |  |  |  |  |  |  |
| Age, mean (SD), y | 42.7 (13.6) | 52.3 (13.8) | 0.703 | 51.3 (12.8) | 50.9 (13.6) | 0.032 |
| Female, % | 86.0 | 68.8 | 0.420 | 73.7 | 73.3 | 0.011 |
| White, % | 77.4 | 75.6 | 0.041 | 76.5 | 75.8 | 0.015 |
| Selected diagnoses |  |  |  |  |  |  |
| Type 2 diabetes, % | 40.9 | 63.4 | 0.462 | 63.4 | 61.9 | 0.031 |
| Hypertension, % | 41.2 | 59.3 | 0.368 | 56.4 | 56.4 | 0.001 |
| Ischemic heart disease, % | 7.5 | 30.3 | 0.611 | 21.8 | 23.4 | 0.040 |
| Obesity/overweight, % | 57.5 | 41.3 | 0.330 | 41.1 | 42.9 | 0.036 |
| Mood disorder, % | 69.1 | 67.4 | 0.038 | 65.2 | 66.5 | 0.028 |
| Anxiety disorder, % | 62.6 | 57.8 | 0.098 | 54.7 | 57.9 | 0.065 |
| PTSD, % | 27.4 | 24.2 | 0.073 | 24.5 | 24.4 | 0.004 |
| Substance use disorder, % | 30.5 | 44.4 | 0.290 | 39.9 | 41.5 | 0.033 |
| Prior suicide attempt (T14.91), % | 1.9 | 2.3 | 0.029 | 1.7 | 2.2 | 0.031 |
| Prior drug poisoning (T36-T50), % | 8.5 | 15.5 | 0.216 | 12.5 | 13.7 | 0.034 |
| Selected medications (prior year) |  |  |  |  |  |  |
| Antidepressant, % | 58.7 | 58.7 | <0.001 | 56.1 | 57.6 | 0.029 |
| Antipsychotic, % | 38.5 | 43.7 | 0.106 | 41.9 | 42.3 | 0.009 |
| Mood stabilizer (any), % | 20.6 | 19.6 | 0.025 | 18.6 | 18.8 | 0.005 |
| Utilization (prior year) |  |  |  |  |  |  |
| Emergency department visits, % | 40.7 | 51.9 | 0.227 | 47.4 | 49.5 | 0.041 |
| Inpatient encounters, % | 25.4 | 46.0 | 0.442 | 38.9 | 41.4 | 0.052 |
| CPT 90792 utilization, % | 8.6 | 8.8 | 0.007 | 8.2 | 8.9 | 0.023 |

SD, standard deviation; SMD, standardized mean difference; PTSD, post-traumatic stress disorder. All post-match SMDs <0.10.

### Primary outcome and component analysis

Over 365 days, 222 GLP-1 patients (9.4%) and 305 SGLT2 patients (12.9%) experienced the primary composite outcome (Table 2). GLP-1 initiation was associated with significantly lower risk (OR 0.700, 95% CI 0.583–0.840; risk difference −3.5%, 95% CI −5.3% to −1.7%; p<0.001). Kaplan-Meier analysis confirmed significantly longer time to first event (HR 0.674, 95% CI 0.567–0.801; log-rank p<0.001), with proportional hazards satisfied (Schoenfeld p=0.534) (Fig 2A). At 365 days, 89.3% of GLP-1 patients remained event-free versus 84.5% of SGLT2 patients.

**Fig 2.**
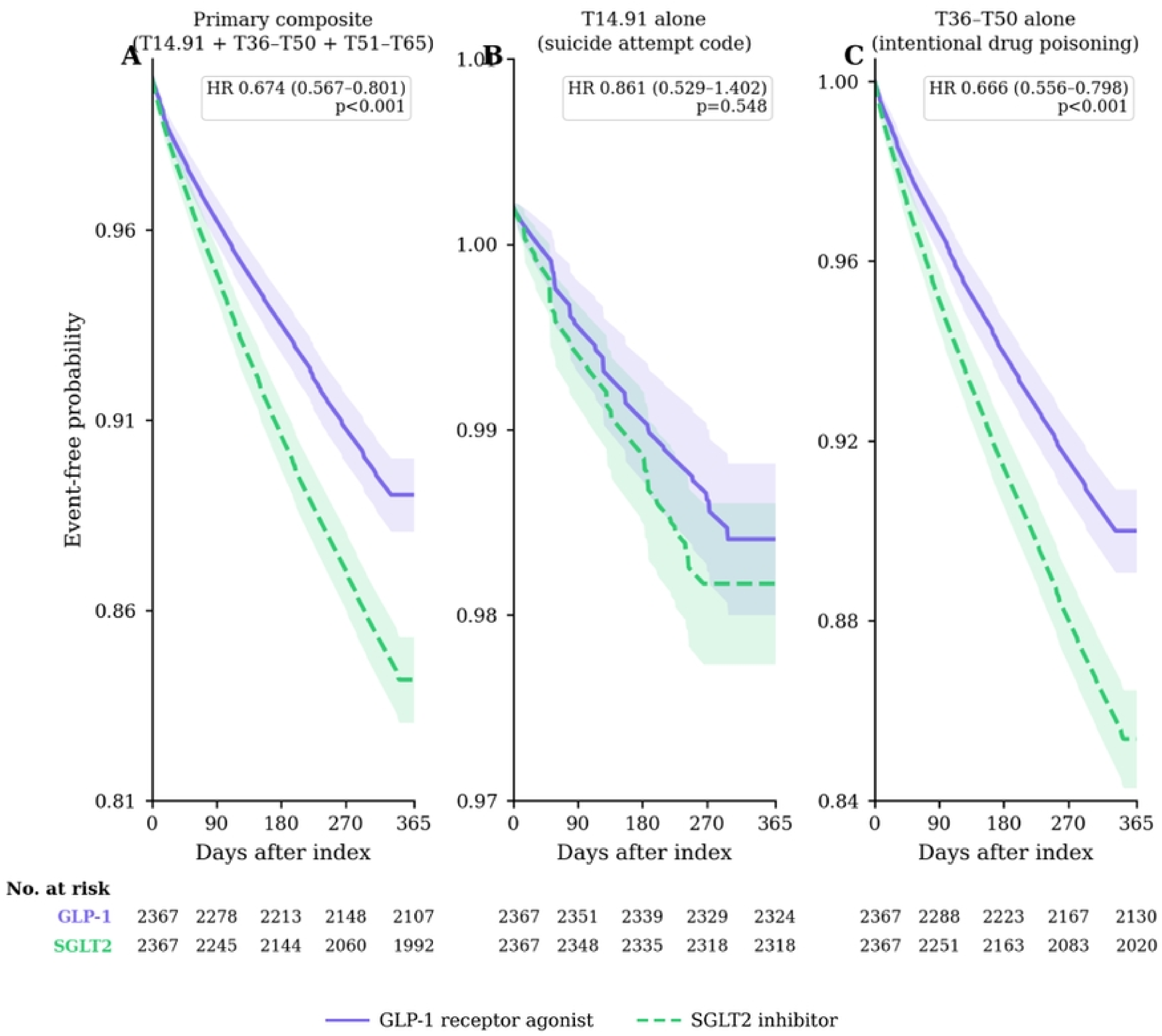
Kaplan–Meier event-free survival curves for the primary composite outcome and prespecified component outcomes. Panel A: Primary composite (T14.91 + T36–T50 + T51– T65). Panel B: T14.91 (suicide attempt) alone — note overlapping curves demonstrating the null association. Panel C: T36–T50 (intentional drug and medication poisoning) alone. All panels: 365-day post-index follow-up, mutually exclusive propensity-matched cohort (n=2,367 per group). Purple solid: GLP-1 receptor agonist. Green dashed: SGLT2 inhibitor. Shaded areas: approximate 95% CIs. Numbers at risk at 90-day intervals below each panel. Curves reconstructed from TriNetX-reported summary statistics.

**Table 2.** Primary and secondary outcomes in the propensity-matched cohort, 365-day post-index window (n=2,367 per group).

| **Outcome** | **GLP-1 n (%)** | **SGLT2 n (%)** | **OR (95% CI)** | **p** | **HR (95% CI)** | **p** | **PH p** |
|---|---|---|---|---|---|---|---|
| Primary outcome |  |  |  |  |  |  |  |
| Suicide attempt composite | 222 (9.4%) | 305 (12.9%) | 0.700 (0.583–0.840) | <0.001 | 0.674 (0.567–0.801) | <0.001 | 0.534 |
| Component analysis |  |  |  |  |  |  |  |
| T14.91 alone | 31 (1.3%) | 34 (1.4%) | 0.911 (0.558–1.487) | 0.708 | 0.861 (0.529–1.402) | 0.548 | 0.882 |
| T36-T50 alone (drug poisoning) | 202 (8.5%) | 281 (11.9%) | 0.693 (0.572–0.838) | <0.001 | 0.666 (0.556–0.798) | <0.001 | 0.474 |
| T51-T65 alone (toxic substances) | 25 (1.1%) | 26 (1.1%) | 0.961 (0.553–1.669) | 0.888 | 0.902 (0.521–1.561) | 0.711 | 0.372 |
| Secondary outcomes |  |  |  |  |  |  |  |
| NSSI | 35 (1.5%) | 41 (1.7%) | 0.851 (0.540–1.342) | 0.488 | 0.804 (0.512–1.262) | 0.342 | 0.209 |
| Hospitalizations<sup>b</sup> | 591 (25.0%) | 790 (33.4%) | 0.664 (0.585–0.754) | <0.001 | 0.655 (0.589–0.729) | <0.001 | <0.001<sup>a</sup> |
| ED visits<sup>b</sup> | 913 (38.6%) | 1033 (43.6%) | 0.811 (0.722–0.911) | <0.001 | 0.790 (0.723–0.864) | <0.001 | 0.087 |
| Psych eval (90792) | 96 (4.1%) | 169 (7.1%) | 0.550 (0.425–0.711) | <0.001 | 0.528 (0.411–0.678) | <0.001 | 0.697 |
| New psych medications<sup>b</sup> | 1469 (62.1%) | 1597 (67.5%) | 0.789 (0.700–0.889) | <0.001 | 0.777 (0.724–0.834) | <0.001 | <0.001<sup>a</sup> |
| Negative control |  |  |  |  |  |  |  |
| Upper respiratory infection | 343 (14.5%) | 284 (12.0%) | 1.243 (1.050–1.471) | 0.011 | 1.147 (0.980–1.343) | 0.086 | 0.265 |

OR, odds ratio; CI, confidence interval; HR, hazard ratio; PH, proportional hazards; NSSI, nonsuicidal self-injury; ED, emergency department.
<sup>a</sup> Proportional hazards assumption violated; see Table 3 for time-stratified analyses.
<sup>b</sup> Time-stratified analyses conducted; HR represents the average effect over the full 365-day window.

Pre-specified component analysis revealed the defining dissociation of this study. T14.91 (suicide attempt) alone showed a null association: 31 GLP-1 versus 34 SGLT2 events; OR 0.911 (95% CI 0.558–1.487); HR 0.861 (p=0.548) (Fig 2B and 2C). This null result was reproduced across both 1-year and 3-year observation windows (3-year OR 0.855, p=0.459), establishing it as a definitive finding across multiple analytical approaches. In contrast, T36–T50 intentional drug and medication poisoning showed a robust significant association: 202 GLP-1 versus 281 SGLT2 events; OR 0.693 (95% CI 0.572–0.838); HR 0.666 (95% CI 0.556–0.798; p<0.001); proportional hazards satisfied (Schoenfeld p=0.474). T51–T65 was null (25 vs 26 events; OR 0.961, p=0.888).

### Secondary outcomes

GLP-1 initiation was associated with significantly lower rates across multiple secondary outcomes (Table 2). All-cause hospitalization showed the largest effect (25.0% vs 33.4%; OR 0.664, 95% CI 0.585–0.754; p<0.001) and was also significant on frequency analysis (mean 3.34 vs 3.93 admissions; p=0.024). ED visits were lower in binary prevalence (38.6% vs 43.6%; OR 0.811, 95% CI 0.722–0.911; p<0.001) and frequency (mean 3.56 vs 4.36; p=0.005). Psychiatric diagnostic evaluations showed the largest proportional reduction (4.1% vs 7.1%; OR 0.550, 95% CI 0.425–0.711; HR 0.528; p<0.001) with proportional hazards satisfied. New psychiatric medication starts were less frequent and delayed in the GLP-1 group (62.1% vs 67.5%; median 119 vs 65 days to first prescription; OR 0.789, HR 0.777; p<0.001). NSSI was directionally protective but did not reach significance in either window (1-year OR 0.851, p=0.488; 3-year OR 0.890, p=0.523), likely reflecting limited statistical power with 35–65 events per group.

Proportional hazards were violated for hospitalization, ED visits, and new medications (all Schoenfeld p<0.01), prompting the time-stratified analyses described below.

### Time-stratified analyses for outcomes with non-proportional hazards

Time-stratified analyses were conducted for the three outcomes with proportional hazards violations. Both strata used the full primary matched cohort (n=2,367 per group), with all matched patients having complete follow-up data available in both windows. Results are presented in Table 3.

**Table 3.** Time-stratified analyses for outcomes with non-proportional hazards (n=2,367 per group in both strata).

| **Outcome / Period** | **GLP-1 %** | **SGLT2 %** | **OR (95% CI)** | **p** | **HR (95% CI)** | **p** | **PH p** | **Survival at end** |
|---|---|---|---|---|---|---|---|---|
| All-cause hospitalization |  |  |  |  |  |  |  |  |
| Days 1–90 | 12.4% | 20.9% | 0.538 (0.459–0.629) | <0.001 | 0.542 (0.469–0.627) | <0.001 | 0.001<sup>a</sup> | GLP-1 87.1% vs SGLT2 77.9% |
| Days 91–365 | 19.3% | 22.3% | 0.829 (0.720–0.954) | 0.009 | 0.783 (0.691–0.887) | <0.001 | 0.432 | GLP-1 77.0% vs SGLT2 71.8% |
| Emergency department visits |  |  |  |  |  |  |  |  |
| Days 1–90 | 20.7% | 26.5% | 0.721 (0.630–0.825) | <0.001 | 0.720 (0.639–0.810) | <0.001 | 0.134 | GLP-1 78.4% vs SGLT2 71.6% |
| Days 91–365 | 30.9% | 33.0% | 0.909 (0.804–1.027) | 0.127 | 0.847 (0.766–0.937) | 0.001 | 0.846 | GLP-1 63.5% vs SGLT2 58.6% |
| New psychiatric medication starts |  |  |  |  |  |  |  |  |
| Days 1–90 | 43.0% | 52.8% | 0.674 (0.601–0.756) | <0.001 | 0.700 (0.644–0.760) | <0.001 | <0.001<sup>a</sup> | GLP-1 55.8% vs SGLT2 45.4% |
| Days 91–365 | 50.0% | 48.5% | 1.061 (0.947–1.189) | 0.309 | 0.968 (0.892–1.050) | 0.430 | 0.089 | GLP-1 42.2% vs SGLT2 40.2% |

OR, odds ratio; CI, confidence interval; HR, hazard ratio; PH, proportional hazards.
<sup>a</sup> Proportional hazards assumption violated within this stratum; OR and end-of-period survival probability are the primary effect estimates.
Both strata use the full primary matched cohort (n=2,367 per group); no re-matching was required as all patients had complete follow-up data in the mutually exclusive cohort.

All three outcomes showed substantially larger effect sizes in days 1–90 that attenuated considerably by days 91–365, with proportional hazards satisfied in the later stratum for all outcomes. For hospitalization, the early-period OR was 0.538 (95% CI 0.459–0.629; HR 0.542; p<0.001) — a nearly 50% reduction in odds — attenuating to OR 0.829 (95% CI 0.720–0.954; HR 0.783; p=0.009) in the later period; both strata remained significant. For ED visits, the early OR was 0.721 (95% CI 0.630–0.825; p<0.001) with proportional hazards satisfied in the early window (Schoenfeld p=0.134), attenuating to a null binary result at days 91–365 (OR 0.909; p=0.127), though the KM hazard ratio remained significant (HR 0.847; p=0.001). For new psychiatric medication starts, the pattern was most pronounced: OR 0.674 (p<0.001) in days 1–90, becoming completely null at days 91–365 (OR 1.061; p=0.309), confirming that the psychiatric medication escalation difference between groups is entirely concentrated in the pharmacodynamic titration period.

### Three-year sensitivity analysis

In the 3-year sensitivity analysis (S1 Table; n=2,431 matched pairs), the primary composite (OR 0.835, p=0.018) and T36–T50 (OR 0.812, p=0.008) remained significant, while T14.91 remained null (OR 0.855, p=0.459). All-cause hospitalization was the most durable secondary finding (OR 0.819, p=0.001). ED visits (OR 0.976, p=0.667), 90792 (OR 0.870, p=0.163), and new medications (OR 0.902, p=0.104) were no longer binary-significant, though KM associations remained for hospitalization and 90792. NSSI was null at 3 years (OR 0.890, p=0.523).

### Negative control outcome

Upper respiratory infection showed a significant binary excess in the GLP-1 group at 1 year (14.5% vs 12.0%; OR 1.243, 95% CI 1.050–1.471; p=0.011) but not on time-to-event analysis (HR 1.147, p=0.086). This dissociation, binary significant but KM null, indicates the URI excess reflects greater frequency of return healthcare visits rather than differential time to first presentation. At 3 years, both binary and KM URI associations were significant (OR 1.478; HR 1.259; both p<0.001), indicating progressive accumulation of care-engagement differences with extended follow-up. To directly characterize ambulatory contact patterns, we conducted a post-hoc exploratory analysis of all-cause ambulatory visit rates over a 3-year observation window in a slightly modified re-matched cohort (n=2,357 per group; all SMDs <0.10) due to minor variation in contributing health care organization response during this analysis run. GLP-1 patients had significantly higher rates of any ambulatory contact (94.1% vs 90.3%; OR 1.709, 95% CI 1.373–2.128; p<0.001) and substantially more ambulatory visits over the observation period (mean 57.0 vs 46.4 visits; p<0.001), while time to first ambulatory visit was similar between groups (median 12 vs 11 days; HR 1.051, p=0.097). These findings confirm that GLP-1 patients engage with routine outpatient care more frequently over time, not that they access it sooner.

## Discussion

In this propensity-matched cohort study of 4,734 patients with BPD, GLP-1 receptor agonist initiation was associated with broad and consistent reductions in psychiatric instability compared with SGLT2 inhibitor initiation across multiple outcome domains. The findings are supported by well-balanced propensity matching with all SMDs below 0.10, a pre-specified mechanism-stratified outcome decomposition that addresses a fundamental limitation in the existing GLP-1 and suicidality literature, and a pre-specified 3-year sensitivity analysis demonstrating durability of the primary associations. To our knowledge, this is the first systematic investigation of GLP-1 receptor agonist effects on psychiatric outcomes specifically in a BPD population.

The central finding, and the one most directly relevant to current debate about GLP-1 and suicidality, is the definitive dissociation between T14.91 and T36–T50 across multiple analytical approaches. T14.91 showed OR 0.911 at 1 year and OR 0.855 at 3 years, both null, confirming the absence of any signal. T36–T50 showed OR 0.693 at 1 year and OR 0.812 at 3 years, both significant, with proportional hazards satisfied in both windows. This dissociation challenges how prior literature on GLP-1 and suicidality should be interpreted: studies using T14.91 as the sole outcome may have been measuring the wrong outcome in BPD populations where intentional medication overdose is the dominant mechanism. The question here and arguably more pertinent to practice is not whether GLP-1 reduces T14.91-coded suicide attempts but whether it reduces the impulsive overdose behavior that characterizes BPD-specific suicidality. Notably, the specificity of the signal to medication poisoning combined with the null T51–T65 result (non-medicinal toxic substances) is consistent with knowledge of high prevalence of medication overdoses as means to attempt suicide in this population and may also be artifact of only 25 vs 26 events coded as T51–T65.

The mechanism by which GLP-1 receptor activation might reduce impulsive medication overdose is biologically grounded. GLP-1 receptors in the nucleus accumbens and prefrontal cortex modulate dopaminergic reward signaling and executive inhibitory control [4]. In BPD, impulsive self-harm characteristically occurs during acute emotional dysregulation as a reward-seeking behavior aimed at rapid emotional relief, not primarily as deliberate suicidal planning. GLP-1–mediated modulation of the mesolimbic reward system is a pharmacologically plausible mechanism for reducing the impulsive component of overdose behavior specifically. This interpretation is further supported by the growing literature on GLP-1 effects on addictive and compulsive behavior, where reward circuit modulation appears to be the common thread [5].

The time-stratified analyses provide a second layer of clinically informative findings. The GLP-1 protective effect on hospitalization, ED visits, and new psychiatric medications was substantially larger in the first 90 days — the pharmacodynamic titration and early steady-state period — and attenuated thereafter. The new medication escalation signal was entirely concentrated in days 1–90 and completely null beyond day 90, suggesting that the window of greatest clinical differentiation is the early post-initiation period. Three non-mutually-exclusive mechanisms may explain this temporal pattern: genuine pharmacodynamic benefit operating most strongly during titration and early receptor sensitization; depletion of susceptible patients, whereby SGLT2 patients who destabilize early are effectively removed from the at-risk pool for subsequent events; and GLP-1 discontinuation due to gastrointestinal adverse effects during titration, which is common and would dilute the intent-to-treat effect in later windows.

Distinguishing these mechanisms requires prospective studies with adherence monitoring and behavioral endpoints.

The negative control and contextualizing analyses reveal a coherent pattern that directly addresses the most important threat to validity in this study. URI binary prevalence was significantly higher in the GLP-1 group at 1 year (OR 1.243, p=0.011) and substantially so at 3 years (OR 1.478, p<0.001), while time-to-first-URI did not differ significantly at 1 year (HR 1.147, p=0.086), indicating that the URI excess reflects greater frequency of return healthcare visits rather than differential initial care access. An exploratory analysis of all-cause ambulatory visit rates over a 3-year window confirmed and extended this finding directly: GLP-1 patients had significantly higher rates of any ambulatory contact (OR 1.709, p<0.001) and averaged more than 10 additional ambulatory visits over the observation period, while time to first ambulatory contact was identical between groups (median 12 vs 11 days). The psychiatric diagnostic evaluation finding adds a further layer of specificity: GLP-1 patients had dramatically fewer CPT 90792 encounters — formal psychiatric severity assessments ordered at clinical discretion — while simultaneously having more routine outpatient contact. Taken together, the URI, ambulatory visit, and psychiatric outcome findings reveal a coherent and internally consistent pattern: GLP-1 patients had greater routine healthcare contact across the observation period, yet significantly fewer hospitalizations, fewer emergency department visits, and fewer psychiatric diagnostic evaluations requiring formal severity assessment. This is the opposite of what administrative undercoding or disengagement confounding would produce. If differential healthcare engagement were driving apparent reductions in psychiatric events through reduced detection, one would expect fewer events coded across all domains, yet GLP-1 patients generate more routine encounter codes while showing fewer crisis codes. The directional divergence between increased routine contact and decreased crisis utilization may be consistent with a genuine reduction in psychiatric instability rather than an artifact of differential healthcare engagement and constitutes the strongest internal evidence in this dataset against a pure care-seeking confounding explanation. Lastly, even if increased outpatient care utilization is the mechanism by which suicidality decreased, this data may implicate use of GLP-1 medication as a driver for this care utilization and the result remains less acute/expensive services used.

Several limitations warrant consideration. As an observational study, causal inference is not established and residual confounding by unmeasured variables including therapeutic alliance, treatment engagement, and prescriber characteristics cannot be excluded. The exclusion of patients with prior exposure to the comparator drug class, while preserving the integrity of the comparison, may reduce generalizability to clinical settings where sequential prescribing of both drug classes is common. GLP-1 adherence and duration are not captured in the TriNetX platform; the analysis reflects intent-to-treat effects and likely underestimates the association in sustained users. For outcomes with proportional hazards violations in the early time-stratified window, restricted mean survival time analysis would be methodologically preferred but requires patient-level data unavailable in the federated network architecture. The T36–T50 and T51–T65 code ranges include accidental poisonings, events of undetermined intent, and consequences of underdosing in addition to intentional self-harm, and the TriNetX platform does not permit filtering by the intent-specifying character within ICD-10 code ranges. The proportion of genuinely accidental poisoning events is expected to be low in a population with the demographic profile of this cohort; however, some non-intentional or underdosing events may have been captured. Capturing all dangerous poisoning events regardless of intent coding may also reflect the real-world clinical reality of BPD-associated overdose, where intent is frequently ambiguous at emergency presentation and intentional events are systematically under-coded due to stigma and patient denial. The ambulatory visit analysis was conducted over a 3-year observation window in a slightly modified re-matched cohort due to minor variation in contributing health care organization response at the time of that query; all post-match SMDs remained below 0.10. The NSSI outcome was underpowered with fewer than 70 events per group across all windows; the directionally consistent but non-significant associations should be interpreted cautiously. Finally, generalizability to demographic groups underrepresented in this predominantly female, middle-aged sample requires further study.

The clinical implications of these findings are substantial. GLP-1 receptor agonists are already widely prescribed in BPD patients for metabolic indications: antipsychotic-associated weight gain, diabetes, and cardiometabolic risk. The present data suggests this clinically indicated pharmacotherapy may simultaneously address psychiatric instability through impulsive behavior circuits. The null T14.91 finding cautions against framing GLP-1 prescription as a broad suicide prevention strategy, while the T36–T50 signal supports targeted attention to medication overdose risk — the specific behavior most likely to be modulated by GLP-1 reward circuit effects. A prospective trial with mechanism-disaggregated suicide attempt outcomes, behavioral measures of impulsivity, and adherence monitoring is the appropriate next step.

## Conclusions

In a propensity-matched cohort study of patients with borderline personality disorder using a mutually exclusive active comparator design, GLP-1 receptor agonist initiation was associated with significantly reduced intentional drug poisoning, all-cause hospitalization, emergency department utilization, and psychiatric care intensity compared with SGLT2 inhibitor initiation. The definitive null association for directly coded suicide attempts (confirmed across 1-year and 3-year observation windows) combined with robust reduction in intentional drug poisoning, suggests a mechanism-specific signal consistent with GLP-1 modulation of impulsive overdose behavior rather than broad suicidality protection. Time-stratified analyses demonstrate that utilization benefits are concentrated in the first 90 days following initiation. These findings support the clinical plausibility of GLP-1 receptor agonists as pharmacological adjuncts in BPD management and provide a rigorous evidence base for prospective investigation.

## Data Availability

No data was generated by this study. The following existing data sources were used: TriNetX Research database.

## Supporting information

**S1 Table. Three-year sensitivity analysis of primary and secondary outcomes using a 1095-day post-index observation window in the propensity-matched cohort (n=2,431 per group).**

